# Dynamic frictional resistance reveals mechanisms of impaired evacuation in dyssynergic defecation based on the Rome V criteria

**DOI:** 10.64898/2026.11.29.26369236

**Authors:** Bhavesh Patel, Giuliana Barron Del Solar, Xiaomei Guo, Danielle Long, Abeer Aziz, Delaram Asadi, Hannah Springfield, Karlo Fidel, Fouad J Moawad, Satish S.C. Rao, Hans Gregersen

## Abstract

**Background & Aims:** Dyssynergic defecation (DD) is assessed with anorectal manometry (ARM) and balloon expulsion testing (BET), but pressure phenotypes incompletely explain evacuation failure. We tested whether frictional resistance during actual evacuation identifies clinically relevant mechanisms beyond manometric phenotype.

**Methods:** Synchronized Fecobionics recordings from 42 women with DD based on the Rome V criteria and 20 healthy women were analyzed. Fecobionics simultaneously measured axial rear and front pressures, rectoanal pressure gradient (RAPG), geometry, and motion during seated evacuation. Peak friction force, time-integrated friction (friction impulse), and pressure-defined active-phase friction were computed and related to evacuation outcome, BET, symptoms, geometry, and ARM phenotype.

**Results:** Peak friction force was similar in DD and controls (7.90 vs 7.33 N; P=0.43), whereas friction impulse was greater in DD (109 vs 32.3 N·s; P<0.001). During active defecation, DD had greater friction impulse (68.6 vs 17.1 N·s; P<0.001), greater mean friction force (2.80 vs 1.51 N; P=0.024), and longer active duration (20.4 vs 10.3 s; P=0.023). Ten patients could not evacuate the Fecobionics device; they had lower peak friction force but greater friction impulse. Rear pressure and RAPG did not differ by evacuation success, and lower peak friction force persisted after pressure normalization. Friction impulse was greater with BET failure and correlated with BET duration. Conventional ARM phenotype did not stratify major mechanical outcomes.

**Conclusions:** DD is characterized by prolonged frictional burden and inefficient pressure-to-passage conversion rather than uniformly high peak friction force. Dynamic evacuation measurements provide clinically relevant mechanistic information not captured by simulated manometric phenotypes.

## INTRODUCTION

Effective defecation requires coordinated propulsion, anal and puborectalis relaxation, outlet opening, and forward stool movement. In dyssynergic defecation (DD), these processes can become uncoupled. Anorectal manometry (ARM) and balloon expulsion testing (BET) are established clinical tests, but they frequently provide discordant information and do not directly quantify the mechanical resistance encountered by stool during passage.^1–5^

Pressure alone may be insufficient to explain why evacuation succeeds or fails. Instead, defecation mechanics must account for the frictional shear forces generated at the interface between the stool and the anorectal wall, where stool velocity is directly limited by mucosal lubrication and tissue surface resistance. By modeling the process through fluid dynamics, we can better analyze how variations in stool viscosity and wall friction determine evacuation efficiency independently of driving pressure. Prior attempts were based on simple equations like La Place´s law that suffer from many assumptions that do not apply to the process of defecation.^6^ Healthy individuals can show apparently abnormal ARM pressure patterns, whereas patients with similar manometric phenotypes may have very different evacuation performance. ^4,5,7–9^ A clinically useful mechanistic test would therefore measure not only pressure and propulsion but also outlet geometry, resistance, movement, and the conversion of pressure into mechanics of anal passage.

Fecobionics is a deformable stool-simulating device that records axial pressures, geometry, orientation/bending, and movement during actual seated evacuation.^6,10–14^ These signals permit estimation of frictional resistance.^14^ In a previous study, we demonstrated reduced friction force in patients with fecal incontinence, which is consistent with less resistance to the passage of fecal matter, directly acting as a promoter of anal leakage. ^14^ We hypothesized that DD is characterized by prolonged frictional burden and inefficient pressure-to-passage conversion, and that these abnormalities provide clinically relevant information beyond conventional ARM phenotype. Therefore, we compared friction parameters and evacuation mechanics between female DD patients and healthy women and examined associations with evacuation failure, BET, symptoms, propulsive pressure, and anorectal geometry.

## METHODS

### Study population and clinical testing

This secondary analysis used prospectively acquired data from healthy participants and patients with DD studied under institutional review board-approved protocols at participating US centers. The human trial study was conducted in accordance with the principles of the Declaration of Helsinki and was approved by the Advarra Institutional Review Board (Protocol IDs: Pro00052237 and Pro00052237A, and Augusta U IRB approval #1946573) The study was registered at ClinicalTrials.gov with identifier NCT03317938.

Data were collected in the period from February 2021 to October 2025. DD fulfilled the Rome V-based clinical and physiologic criteria used in source studies. Patients with mixed fecal incontinence and DD were not included. Because all 42 DD participants in the present friction force dataset were women, the primary case-control analysis used 20 healthy women. Participants underwent conventional ARM and BET according to the source protocols. BET used a 50-mL balloon in the seated position and was considered failed when expulsion was not achieved within 120 seconds. Clinical variables included the Agachan constipation score and PAC-QOL when available.^15^

### Fecobionics device and physiologic meaning of signals

Fecobionics is an untethered, deformable stool surrogate 10 cm long with a 9-cm-long distensible bag. The wireless device contains axial pressure sensors at the rear and front, a bag-pressure sensor, motion processing units at both ends, and seven impedance-planimetry channels that measure cross-sectional area by impedance planimetry along the bag. Cross-sectional areas were converted to diameters.^6, 10–14^ Rear pressure represents the proximal driving pressure applied to the device; front pressure represents the distal pressure encountered at the outlet; the rectoanal-pressure gradient (RAPG) was calculated as rear minus front pressure. Bend angle was calculated from the relative 3D orientation of the front and rear motion-processing units and was used as a dynamic proxy for anorectal configuration while the device spanned the puborectalis region. Serial diameters describe dynamic outlet opening. Pressure-motion data were sampled at 50 Hz and geometry data at 20 Hz in the wireless system.

In simple terms, friction is defined as the axial resistance opposing relative sliding between the stool surrogate and the anorectal wall **(Figure 1 left).** It is not synonymous with anal pressure: friction force depends on the axial pressure acting on the device, balloon pressure, device-wall contact and geometry, gravity, acceleration, lubrication, bending of the device, and whether the device enters and traverses the outlet. Thus, a high instantaneous friction force peak can occur during terminal passage, whereas a patient who never reaches passage may have a lower peak but remain exposed to resistance for much longer. The full force-balance equations and signal definitions are provided in **Supplementary Methods**.

**Figure 1.**
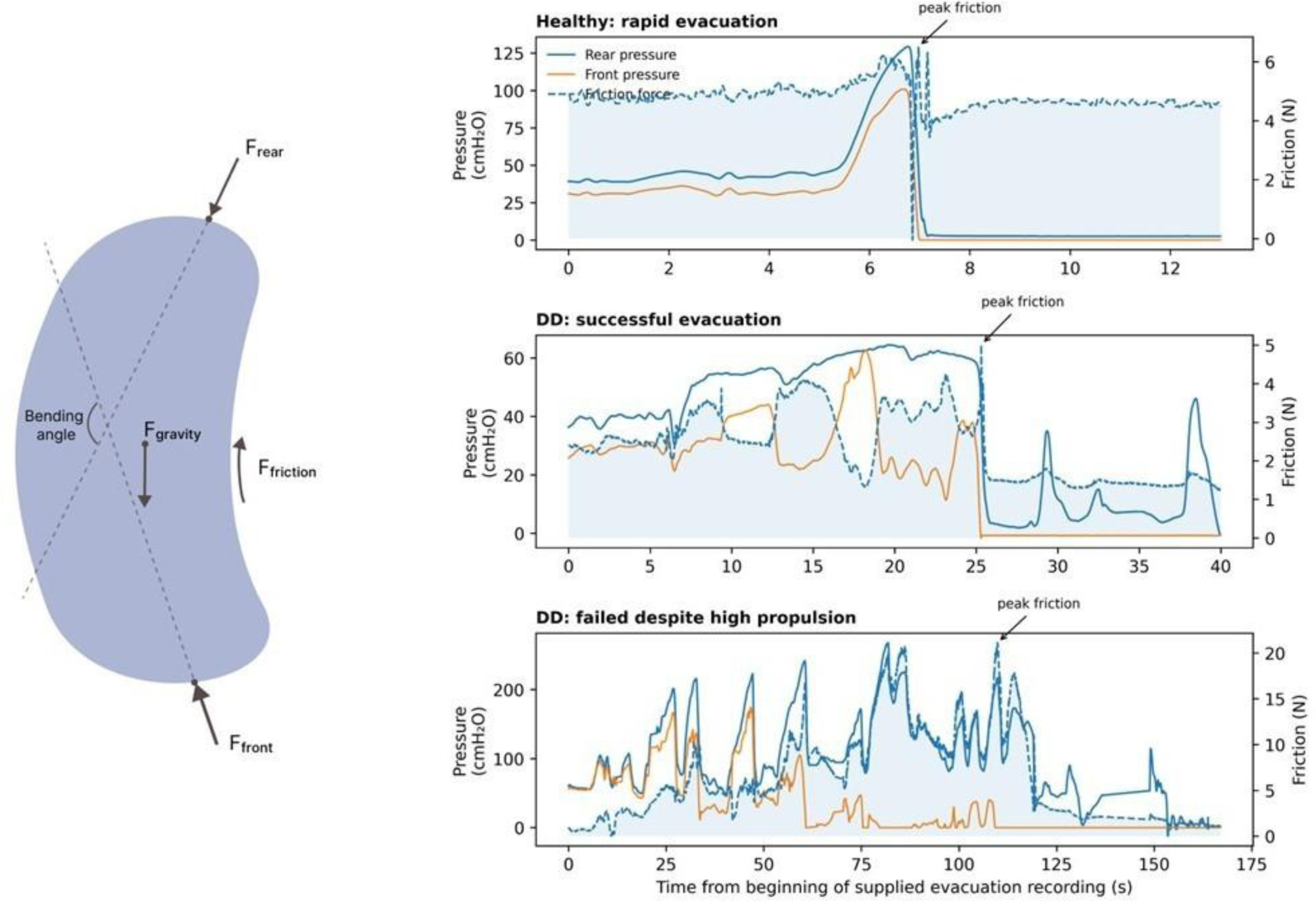
Force balance diagram and recordings. **Left:** What friction means during defecation. Simplified clinician-oriented schematic showing the stool-simulating Fecobionics device, propulsive rear pressure, distal/outlet resistance, device-wall friction, anorectal bend, and outlet opening. Friction is the axial resistance to relative sliding; evacuation depends on conversion of propulsion into forward passage despite this resistance. **Right:** Raw pressure signals to clinically interpretable friction metrics. Representative recordings from a healthy participant **(top),** a DD patient with successful evacuation **(middle),** and a DD patient who failed evacuation **(bottom)** despite high propulsive pressure. The patient who failed evacuation had the device retracted after the 120 second’s attempt. Solid traces show rear and front pressures; the dashed trace shows friction force. The maximum of the friction force trace is peak friction force; the time-integrated area represents friction impulse. A failed evacuation can accumulate a large frictional burden without reaching the terminal friction force peak associated with passage.

### Evacuation protocol and outcome definitions

After rectal insertion of the Fecobionics device, participants were seated on a commode. The bag was filled with body-temperature saline to the urge-to-defecate level or the protocol maximum (100mL), the fill tube was detached, and participants attempted evacuation in privacy.^11,13^ Successful Fecobionics evacuation was defined as expulsion within 120 seconds; attempts lasting 120 seconds were classified as failed. In that case, the subject stopped the attempt, and the device was retracted manually by gently pulling the attached tread. Analyses focused on the evacuation attempt rather than other Fecobionics maneuvers.

### Friction and active-phase metrics

Peak friction force was the largest instantaneous friction force during the analyzed evacuation recording. Friction impulse was the time integral of friction force and is reported in N·s; clinically it represents cumulative frictional burden rather than a single force maximum. Mean friction force was also calculated over the supplied evacuation window. To distinguish prolonged preparation from active evacuation, a pressure-based algorithm identified the active defecatory interval from the onset of a sustained rear-pressure rise to the terminal pressure drop associated with expulsion; for failed attempts the interval extended to the end of the recording, i.e., 120 seconds. The derived active-phase duration correlated with independently recorded evacuation duration (Spearman ρ=0.83). The active-phase mean friction force and active-phase friction impulse were prespecified mechanistic outcomes. The segmentation algorithm, equations, quality-control procedure, and handling of incomplete raw windows are detailed in **Supplementary Methods.**

### Clinical-mechanistic analyses

BET inability within 120 seconds and Fecobionics inability within 120 seconds were treated as categorical functional outcomes. BET duration was capped at 120 seconds for correlation analysis. Agachan score and PAC-QOL analyses were exploratory. Because several related mechanistic variables were examined, symptom correlations were not interpreted as confirmatory unless supported by a prespecified clinical-mechanistic hypothesis.

The primary clinical-mechanistic comparisons were (1) female DD versus healthy women, (2) successful versus failed Fecobionics evacuation within DD, and (3) BET success versus failure. Secondary analyses examined associations of friction parameters with BET duration, constipation and PAC-QOL scores, rear pressure, RAPG, bend angle, diameter, and conventional ARM dyssynergia phenotype.

Because lower peak friction force in non-evacuators may reasonably be attributed to inadequate propulsion, we specifically compared rear pressure and RAPG by evacuation outcome, repeated the peak-friction force comparison among patients with rear pressure <100 cmH₂O, normalized peak friction force to rear pressure and RAPG, and fitted robust pressure-adjusted regression models. A sensitivity analysis excluded the single failed evacuation with exceptionally high rear pressure.

### Statistical analysis

Continuous variables are reported as median (interquartile range). Mann-Whitney U tests were used for 2-group comparisons, Kruskal-Wallis tests for multiple ARM phenotypes, Fisher exact tests for categorical data, and Spearman rank coefficients for associations. Receiver operating characteristic analysis was used for selected case-control comparisons. Pressure-adjusted analyses used regression analysis. Tests were 2-sided with P<0.05 considered statistically significant. Symptom associations were considered exploratory because PAC-QOL was incomplete and multiple physiologic variables were examined. No claim of diagnostic superiority over ARM was made because conventional testing contributed to DD case definition.

## RESULTS

### Case-control findings

The primary cohort comprised 20 healthy women and 42 women with DD **(Table 1).** Fecobionics evacuation was substantially longer in DD. **Figure 1 (right)** show pressure and friction force tracings from the healthy participants and patients who were either evacuators or non-evacuators. Peak friction force did not differ between groups (7.90 vs 7.33 N; P=0.425), whereas whole-window friction impulse was more than threefold greater in DD (109 vs 32.3 N·s; P<0.001; **Figure 2).** During the pressure-defined active phase, DD showed greater friction impulse (68.6 vs 17.1 N·s; P<0.001), greater mean friction force (2.80 vs 1.51 N; P=0.024), and longer active-phase duration (20.4 vs 10.3 s; P=0.023; **Table 1).** These findings indicate that the excess cumulative burden was not explained by duration alone.

**Figure 2.**
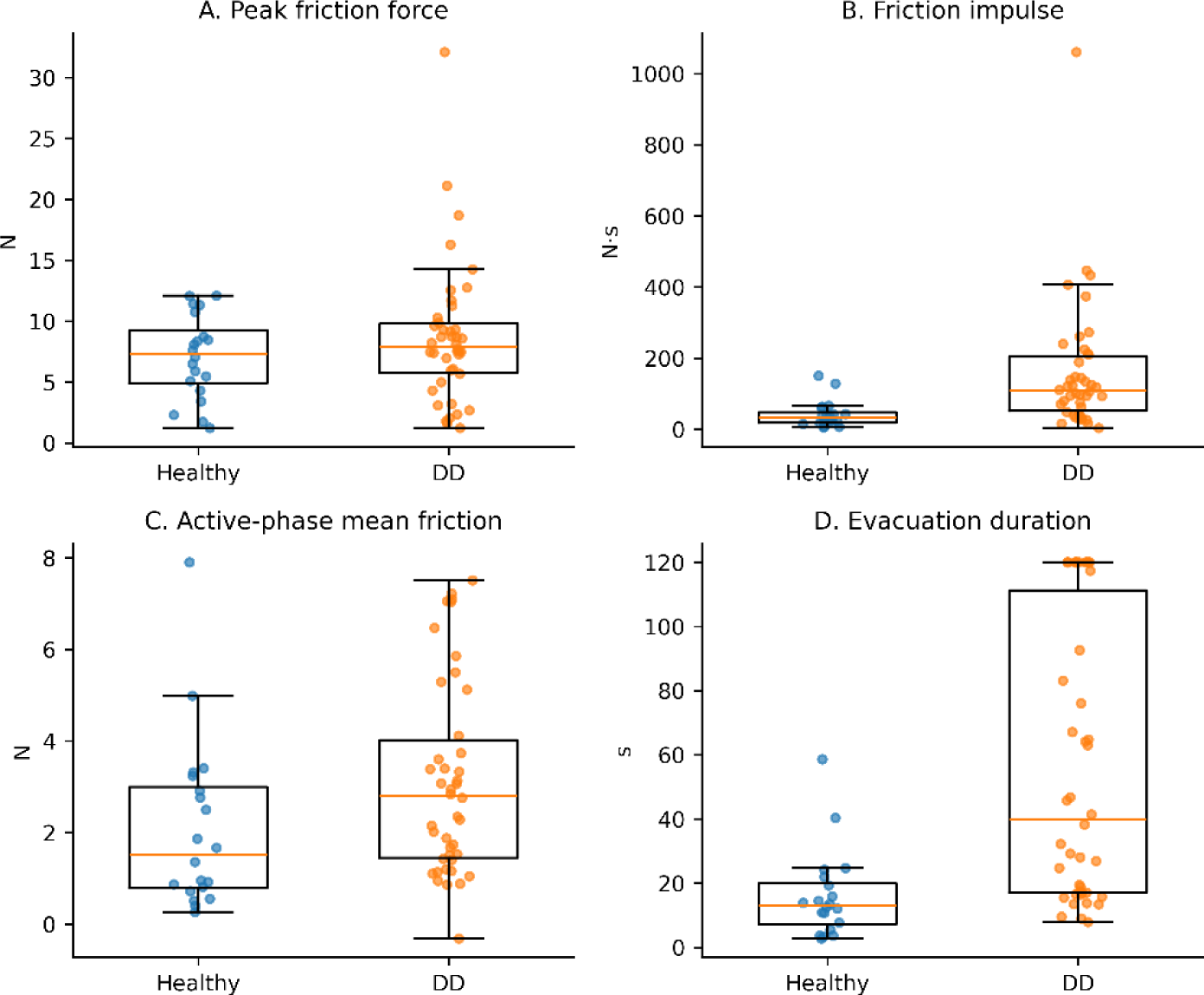
Friction and evacuation mechanics in healthy women and women with dyssynergic defecation (DD). Peak friction force was similar between groups (A), whereas friction impulse (B), active-phase mean friction force (C), and evacuation duration (D) were greater in DD. Boxes show median and interquartile range; points represent individuals.

**Table 1.** Clinical and physiological characteristics of the primary female cohort. Friction and active-phase evacuation metrics.

| **Variable** | **Healthy** | **DD** | **P value** |
|---|---|---|---|
| Participants, n | 20 | 42 | n/a |
| Age, y | 57.5 (50.5–66.0) | 50.0 (39.0–62.8) | 0.18 |
| Constipation score | 2.0 (1.8–4.2) | 15.5 (13.0–19.8) | <0.001 |
| BET failure, n/N (%) | 7/20 (35%) | 24/42 (57%) | n/a |
| Fecobionics evacuation duration, s | 13.0 (7.2–20.0) | 39.9 (17.0–111.2) | <0.001 |
| Maximum rear pressure, cmH<sub>2</sub>O | 128.5 (97.5–160.5) | 94.0 (80.2–114.0) | 0.02 |
| Maximum RAPG, cmH<sub>2</sub>O | 97.5 (68.0–122.5) | 88.5 (76.0–115.5) | 0.88 |
| Peak friction force, N | 7.33 (4.90–9.25) | 7.90 (5.75–9.82) | 0.43 |
| Friction impulse, N·s | 32.3 (19.0–47.8) | 108.9 (52.2–204.7) | <0.001 |
| Mean friction force, N | 1.44 (0.86–2.50) | 2.13 (1.39–3.02) | 0.07 |
| Active-phase duration, s | 10.3 (8.5–12.9) | 20.4 (9.4–91.0) | 0.02 |
| Active-phase friction impulse, N·s | 17.1 (7.6–34.7) | 68.6 (25.3–140.3) | <0.001 |
| Active-phase mean friction force, N | 1.51 (0.79–3.00) | 2.80 (1.45–4.02) | 0.02 |

Data are median (interquartile range) unless otherwise stated. DD, dyssynergic defecation; BET, balloon expulsion test; RAPG, rectoanal pressure gradient.

### Evacuation failure and propulsive pressure

Ten of 42 DD patients failed Fecobionics evacuation. The non-evacuators had lower peak friction force than evacuators (2.73 vs 8.40 N; P=0.014) but substantially greater friction impulse (231 vs 93.7 N·s; P=0.002; **Table 2**; **Figure 3).** Maximum rear pressure and maximum RAPG did not differ significantly by evacuation success. Seven of 10 failures and 18 of 32 successful evacuators had rear pressure <100 cmH₂O (Fisher P=0.49). Among only those with rear pressure <100 cmH₂O, peak friction force remained lower in failures (2.05 vs 7.83 N; P=0.047). Peak friction force normalized to rear pressure or RAPG was also lower in failures, and failure remained independently associated with lower peak friction force after adjustment for rear pressure or RAPG (both P≈0.001).

**Figure 3.**
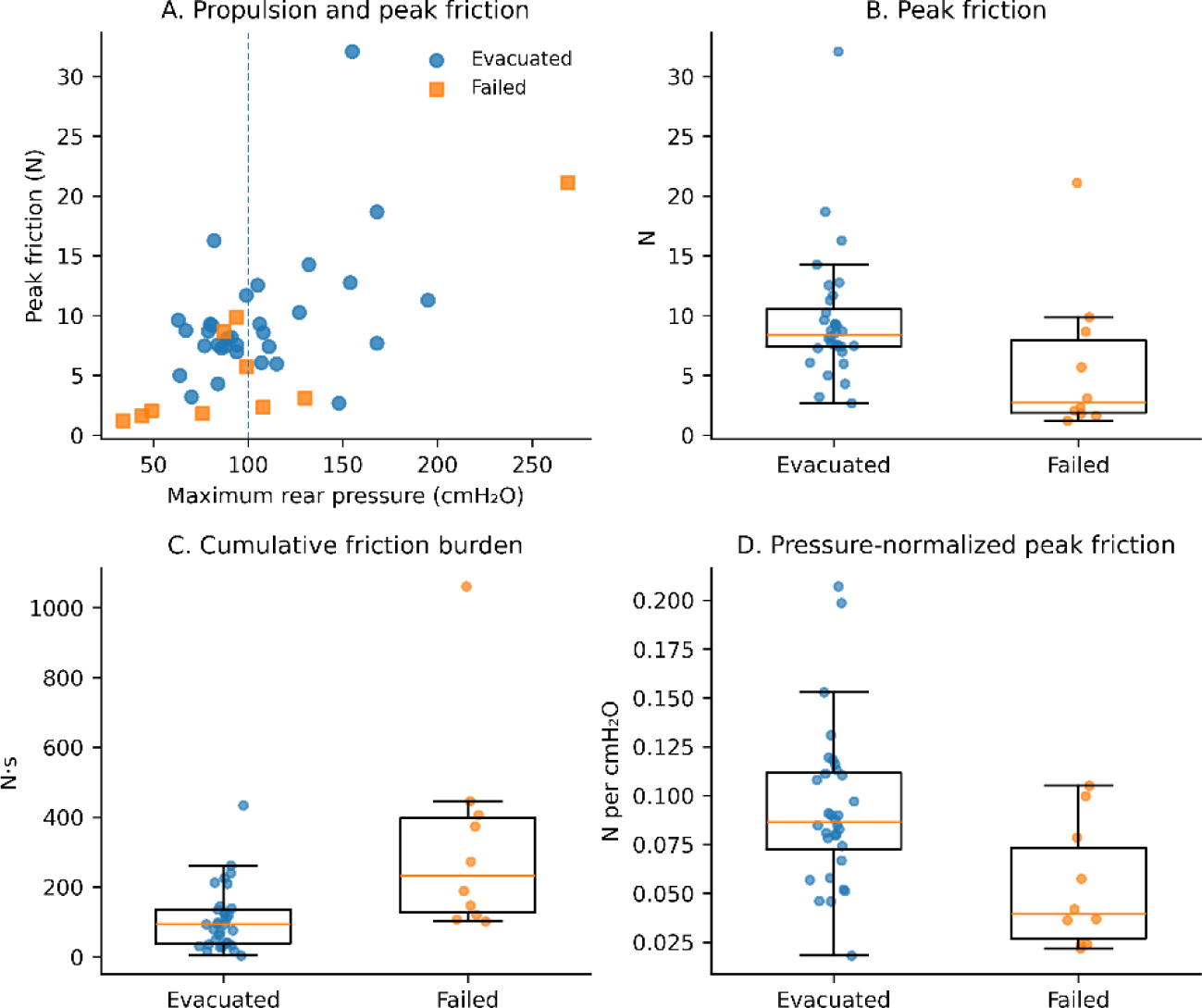
Pressure-to-passage relationships within dyssynergic defecation. Peak friction force increased with propulsive rear pressure, but failed evacuators tended to lie below successful evacuators (A). Failed evacuation was associated with lower peak friction force (B), higher cumulative friction burden (C), and lower pressure-normalized peak friction (D), supporting abnormal conversion of propulsion into passage rather than low propulsion alone.

**Table 2.** Clinical-mechanistic analyses in two subgroups of dyssynergic defecation.

| **Variable** | **Group 1** | **Group 2** | **P value** |
|---|---|---|---|
| Fecobionics outcome | Evacuated (n=32) | Failed (n=10) | n/a |
| Peak friction force, N | 8.40 (7.38–10.53) | 2.73 (1.87–7.93) | 0.01 |
| Friction impulse, N·s | 93.7 (38.6–135.9) | 230.9 (127.6–398.4) | 0.002 |
| Maximum rear pressure, cmH<sub>2</sub>O | 94.0 (81.8–118.0) | 90.5 (55.8–105.8) | 0.35 |
| Maximum RAPG, cmH<sub>2</sub>O | 87.0 (76.8–108.0) | 89.0 (59.5–125.2) | 0.80 |
| Peak friction force/rear pressure | 0.086 (0.072–0.112) | 0.039 (0.027–0.073) | 0.005 |
| BET outcome | Successful | Failed | n/a |
| Friction impulse, N·s | 84.9 (36.3–122.1) | 134.5 (89.9–229.1) | 0.04 |

BET, balloon expulsion test; RAPG, rectoanal pressure gradient.

Representative raw recordings supported passage-dependent interpretation. Successful evacuation commonly culminated in a brief terminal event with a friction force excursion during outlet passage. Failed attempts could show repeated or even very high pressurization without a comparable passage event; one patient failed despite rear pressure of 269 cmH₂O and RAPG of approximately 223 cmH₂O. Supplementary **Figure 3** illustrates the distinction between pressure generation, friction peak force, and cumulative friction burden.

### Clinical and mechanistic associations

Among DD patients, friction impulse was higher in those unable to expel BET (approximately 135 vs 84.9 N·s; P=0.041), and friction impulse correlated with BET duration (ρ=0.42; P=.006; **Figure 4).** Peak friction force correlated with maximum RAPG (ρ≈0.49) and rear pressure (ρ≈0.43), confirming that propulsion contributes to instantaneous friction force. Peak friction force was also inversely associated with minimum bend angle (ρ≈−0.59; P<0.001), supporting a geometry-dependent mechanism. Conventional ARM phenotype did not significantly stratify peak friction force, friction impulse, evacuation duration, bend angle, RAPG, Agachan score, or PAC-QOL. PAC-QOL showed exploratory associations with bend angle and urge/evacuation volume, but these were not treated as confirmatory findings.

**Figure 4.**
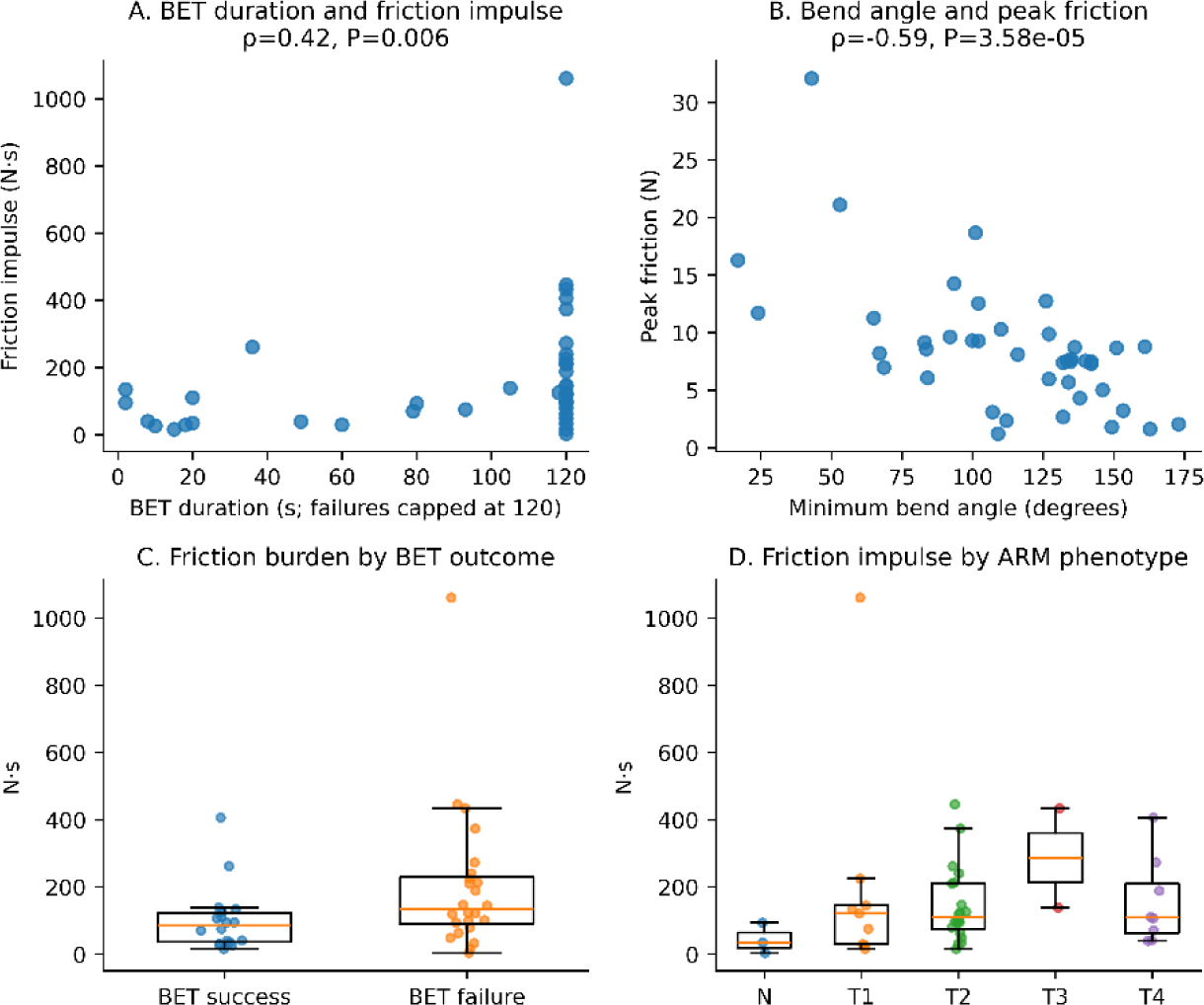
Clinical and mechanistic correlates of friction in dyssynergic defecation. Friction impulse correlated with balloon expulsion test (BET) duration (A). Peak friction force was inversely associated with minimum bend angle (B). BET failure was associated with greater friction impulse (C), whereas conventional anorectal manometry phenotype did not clearly stratify the frictional burden (D).

## DISCUSSION

The main clinical finding is that DD is characterized by a large cumulative frictional burden during actual evacuation rather than a uniformly high instantaneous friction force. Friction impulse was markedly increased in DD, and during the active defecatory phase patients had both longer exposure and higher mean friction force. This distinction matters clinically because a single pressure or force maximum can appear normal while the patient nevertheless spends substantially longer working against outlet resistance. Notably, the rear (driving) pressure and RAPG did not differ between DD evacuator and non-evacuator subgroups, whereas peak friction force and friction impulse differed.

The paradoxically lower peak friction force in non-evacuators is not adequately explained by weak propulsion. Peak friction force correlated with rear pressure and RAPG, but maximum propulsion did not differ by evacuation outcome, the low peak persisted in the <100cmH₂O subgroup and after pressure normalization, and failure remained associated with low peak friction force in pressure-adjusted models. A more plausible complementary mechanism is failure to reach the terminal passage phase, when the device is compressed, deformed, and rapidly displaced through the outlet and the largest instantaneous friction force event often occurs. Non-evacuators can therefore have a low maximum but a very high time-integrated burden.

The association with BET strengthens clinical relevance. BET identifies impaired evacuation but cannot explain why it occurs. Greater friction impulse in BET failures and its correlation with BET duration suggest that dynamic resistance is linked to an established functional outcome. In contrast, conventional ARM phenotype did not stratify the major frictional, geometric, or evacuation abnormalities. This should not necessarily be interpreted as proof that Fecobionics is diagnostically superior to ARM; rather, it shows that actual evacuation contains mechanistic information that is not represented by simulated pressure phenotype alone.

Anorectal geometry may be one source of this additional information. The strong association between bend angle and peak friction force is physiologically plausible because puborectalis relaxation and outlet straightening alter contact, opening, and the direction in which propulsive forces are transmitted.^1,16–18^ The combined findings support a pressure-to-passage framework: propulsion is necessary, but successful evacuation also requires favorable geometry, relaxation, limited sustained resistance, and forward movement.

This framework could eventually have therapeutic relevance. Biofeedback is intended to improve defecatory coordination.^19,20^ A patient with inadequate propulsion may require a different training emphasis from a patient who generates substantial pressure but fails to convert it into passage because of persistent outlet resistance or unfavorable geometry. Prospective studies should determine whether these mechanical phenotypes predict treatment response or can guide individualized biofeedback.

Limitations include secondary analysis across several prospective protocols, an all-female DD cohort, incomplete PAC-QOL data, and the derived nature of active-phase segmentation. Three supplied raw recordings were shorter than the independently recorded evacuation duration and were excluded from analyses requiring a complete whole-attempt integral when appropriate. In failed evacuations, minimum diameter does not necessarily represent anal passage because the device may never reach the same anatomical segment. Friction force is also derived from a force balance that includes pressure and geometry, so some pressure-friction associations are mathematically coupled. Strengths include synchronized raw recordings during actual evacuation, a sex-matched primary comparison, clinically interpretable BET and evacuation outcomes, and explicit testing of the low-propulsion alternative explanation.

## CONCLUSIONS

Dyssynergic defecation is characterized by prolonged frictional burden and inefficient conversion of propulsion into outlet passage. Peak friction force alone does not identify disease, and lower peak friction force in failed evacuation is not explained by low propulsive pressure alone. Combining pressure, geometry, friction parameters, and actual movement may provide clinically meaningful mechanistic phenotypes beyond simulated manometric classification and warrants prospective evaluation for treatment selection and response assessment.

## Author Contributions

The study concept, design and supervision were conceived by BP, FM, SR and HG, acquisition of data by GBDS, XG, DL, AA, DA, HS, and KF, data and statistical analysis by BP, GBDS and HG, interpretation of data by all authors; drafting of the manuscripts by HG; revision of the manuscript before submission by all authors. HG obtained funding.

## Ethical statement and List of relevant reporting guidelines followed

The human trial study was conducted in accordance with the principles of the Declaration of Helsinki and was approved by the Advarra Institutional Review Board (Protocol IDs: Pro00052237 and Pro00052237A, and Augusta U IRB approval #1946573) The study was registered at ClinicalTrials.gov with identifier NCT03317938.

## Data Availability

All data produced in the present study are available upon reasonable request to the authors

## SUPPLEMENTARY MATERIAL

### Mechanical basis of friction-force calculation

Fecobionics records synchronized front and rear axial pressure forces, device orientation, acceleration, and geometry. Axial pressure force at a device end was calculated from the local pressure and cross-sectional area (F = P×A after conversion to SI units). In the stored device coordinate system, the instantaneous friction force was obtained from the axial force balance as:

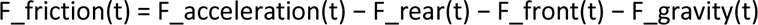

The signs in this expression follow the device z-axis convention in the raw files; front pressure forces are therefore stored with the appropriate direction rather than treated as unsigned magnitudes. The physical interpretation is that the residual axial force required to satisfy the equation of motion is the resistance to relative sliding between the device and anorectal wall. Because contact state, geometry, direction, lubrication, and tissue loading change during evacuation, this friction estimate is dynamic rather than a fixed coefficient of friction.

### Friction metrics

Peak friction was max[F_friction(t)] over the analyzed interval. Mean friction was the arithmetic mean of the instantaneous friction signal. Friction impulse represented accumulated resistance over time and was calculated numerically by trapezoidal integration:

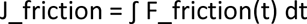

The unit is N·s. For a given mean force, impulse increases with duration; therefore, group differences in impulse were interpreted together with mean active-phase friction and active-phase duration. The analysis also examined peak-friction/rear-pressure and peak-friction/RAPG ratios as sensitivity measures rather than primary physiological indices.

### Pressure-defined active defecatory interval

Raw pressure signals were median-filtered over approximately 0.2 seconds for segmentation only; original friction values were used for force integration. Baseline rear pressure was estimated from the early recording. Active-phase onset was the first sustained rear-pressure rise above baseline by at least 8 cmH₂O or 15% of the observed pressure excursion, whichever was larger, sustained for approximately 0.35 seconds. In successful evacuations, the end point was the strongest sustained terminal fall in the combined rear-plus-bag pressure in the latter portion of the recording, corresponding to device expulsion. In failed evacuations, the end point was the end of the 2-minute recording. The resulting active-phase duration correlated with independently documented evacuation duration (Spearman ρ=0.83).

### Quality control and incomplete recordings

Automated segmentation was visually reviewed in representative healthy, successful-DD, and failed-DD recordings, including low- and high-pressure patterns. Three raw recordings were shorter than the independently recorded evacuation duration. These records were retained for analyses of instantaneous variables when valid, but complete-attempt integrals were interpreted cautiously and excluded from analyses that explicitly required capture of the entire documented attempt.

### Sensitivity analyses addressing propulsion

To test whether the lower peak friction in failed evacuators simply reflected weak propulsion, four complementary analyses were performed: (1) comparison of maximum rear pressure and RAPG between successful and failed evacuation, (2) repetition of the peak-friction comparison within the subgroup with maximum rear pressure <100 cmH₂O, (3) pressure-normalized peak friction using rear pressure and RAPG, and (4) robust regression with evacuation failure and rear pressure or RAPG as simultaneous predictors of peak friction. A further sensitivity analysis excluded the single failed patient with an exceptionally high rear pressure (∼269 cmH₂O).

---

**SUPPLEMENTARY TABLE 1.** Definitions and clinical interpretation of Fecobionics metrics.

| **Metric** | **Definition** | **Unit** | **Clinical interpretation** |
|---|---|---|---|
| Rear pressure | Axial pressure at proximal/rear end | cmH<sub>2</sub>O | Propulsive/driving pressure applied to the stool surrogate |
| Front pressure | Axial pressure at distal/front end | cmH<sub>2</sub>O | Distal/outlet pressure encountered by the device |
| RAPG | Rear pressure − front pressure | cmH<sub>2</sub>O | Net pressure gradient favoring forward passage |
| Peak friction | Maximum instantaneous friction force | N | Largest instantaneous device-wall resistive interaction; often passage dependent |
| Mean active friction | Mean friction during pressure-defined active phase | N | Sustained resistance during active defecatory effort |
| Friction impulse | Time integral of friction force | N·s | Cumulative mechanical burden over the attempt |
| Bend angle | Angle between front and rear device orientations | degrees | Dynamic proxy for anorectal configuration/puborectalis region |
| Diameter | Impedance-derived luminal/device diameter | mm | Dynamic outlet opening and bag geometry |
| Evacuation duration | Time to expel device, capped at 120 s | s | Clinical functional outcome |

